# Frozen brain foundation model representations versus quantitative electroencephalography for predicting neurological outcome after cardiac arrest

**DOI:** 10.64898/2026.12.11.26370282

**Authors:** Peng Chan Huang

**Affiliations:** Department of Neurosurgery, MacKay Memorial Hospital, No. 92, Sec. 2, Zhongshan N. Rd., Zhongshan Dist., Taipei 10449, Taiwan; Ph.D. Program of Interdisciplinary Medicine, National Yang Ming Chiao Tung University, No. 155, Sec. 2, Linong St., Beitou Dist., Taipei 112304, Taiwan

**Keywords:** Cardiac arrest, Electroencephalography, Prognosis, Foundation model, Machine learning, Coma

## Abstract

**Aim:** To determine whether frozen representations from a general-purpose brain foundation model, the Universal Brain Model (UBM), predict poor neurological outcome after cardiac arrest better than conventional quantitative electroencephalography (qEEG).

**Methods:** We analysed 1,020 comatose patients in the International Cardiac Arrest Research (I-CARE) EEG database using the PhysioNet Challenge 2023 partitions (development 714, test 306). From the last 5 minutes of each recording hour we extracted frozen UBM embeddings and 18 qEEG features. Models combining each feature set with clinical variables were selected on validation data by one pre-specified rule and tested at 12, 24, 48 and 72 hours after return of spontaneous circulation. Poor outcome was Cerebral Performance Category 3–5. The analysis plan was deposited before testing; a simpler configuration had been tested earlier.

**Results:** Poor outcome occurred in 202 of 306 test patients (66%). At 72 hours, the area under the receiver operating characteristic curve (AUROC) was 0.893 (95% CI 0.856–0.925) with UBM plus clinical variables and 0.859 (0.817–0.897) with qEEG plus clinical variables (difference 0.034, bootstrap P=0.092); the primary hypothesis was not confirmed. Secondary analyses favoured UBM at 24 hours (0.908 vs 0.807; Holm-adjusted P<0.001) and 48 hours (0.910 vs 0.862; P=0.045); against a logistic comparator the 24-hour difference was 0.047. UBM predictions were well calibrated (72-hour slope 0.97). At a development threshold the 72-hour false-positive rate was 2.9% (95% CI 0.6–8.2%).

**Conclusions:** UBM representations did not significantly outperform qEEG at 72 hours. Possible earlier advantages need external validation; false-positive rates preclude treatment-limitation use.

## Introduction

Most patients who are admitted to hospital comatose after resuscitation from cardiac arrest die in hospital, and many of these deaths follow withdrawal of life-sustaining treatment for a presumed poor neurological prognosis.^1^ Prognostic errors in either direction are therefore consequential. Current European guidelines recommend a multimodal approach in which electroencephalography (EEG) is one of the principal tools, interpreted against standardised definitions of highly malignant patterns.^2,3^ EEG obtained within the first 12–24 hours already carries substantial prognostic information,^4^ but visual interpretation requires expertise that is not available around the clock in many intensive care units.

Machine learning has been applied to post-arrest EEG for almost a decade, from quantitative EEG feature models to convolutional networks trained on raw signals.^5–8^ The International Cardiac Arrest Research (I-CARE) consortium released a multicentre database of more than 1,000 patients,^9^ which served as the basis for the George B. Moody PhysioNet Challenge 2023 with a fixed partition into training, validation and test sets and a scoring rule based on a low false-positive rate.^10^ The best-performing Challenge entries relied on hundreds of engineered features or on networks fitted to the task, in some cases after generic image pretraining.^11–13^ Such models must be retrained for each application and depend on the size of the labelled cohort.

Foundation models offer a different route: a large network is pretrained, largely without labels, on very large and heterogeneous collections of brain recordings, and the resulting representation is then reused for new questions with little or no further training.^14–18^ Whether such general-purpose representations capture the clinically relevant features of the injured, comatose brain is uncertain, because pretraining corpora are dominated by recordings from healthy volunteers and from patients with epilepsy, and recent appraisals have questioned how well foundation models transfer to clinical tasks.^17^ An EEG manifold trained with expert-defined labels has been applied to I-CARE with cross-validation,^19,20^ unlabelled EEG pretraining was used by one Challenge team,^21^ and commercial multimodal language models have been tested on EEG images in a small cohort,^22^ but no large self-supervised, general-purpose brain foundation model has been evaluated on the official Challenge partition and metric. The Universal Brain Model (UBM), released in December 2026, was pretrained as a masked autoencoder on 113,100 hours of recordings from 526 public studies, including 42,300 hours of EEG, and its weights are publicly available for research.^23^

This study aimed to determine whether frozen UBM representations of routine EEG, combined with simple read-outs and without any fine-tuning, predict poor neurological outcome after cardiac arrest at 12, 24, 48 and 72 hours after return of spontaneous circulation (ROSC), and how they compare with clinical variables and with an extended set of conventional quantitative EEG (qEEG) features on the held-out I-CARE test set.

## Methods

### Study design and data source

This was a retrospective prognostic modelling study using the I-CARE EEG database (Brain Data Science Platform, version 2.0, released 29 July 2026; doi:10.60508/2xr5-3368), which contains all 1,020 patients from seven academic hospitals in the United States and Europe.^9,24^ We used the original PhysioNet Challenge 2023 partitions without modification: training (n=607), validation (n=107) and test (n=306); one hospital contributes patients only to the test set.^10^ The released data identify hospitals by six codes (A–F); their correspondence to the seven hospitals is not provided. The statistical analysis plan (version 2.0) and the analysis code were publicly deposited before the test evaluation reported here (doi:10.5281/zenodo.25095296; Supplementary Methods S1). A simpler configuration (version 1.0) had been evaluated once on the test set before this plan was written (Supplementary Methods S1). Reporting follows the TRIPOD+AI statement (Supplementary Table S1).^25^

### Participants and outcome

I-CARE includes adults who remained comatose (Glasgow Coma Scale ≤8) after in-hospital or out-of-hospital cardiac arrest and underwent continuous EEG monitoring. Neurological outcome was the best Cerebral Performance Category (CPC) at 3–6 months, assessed by telephone interview in two centres and by chart review in five,^9,26^ and was dichotomised as good (CPC 1–2) or poor (CPC 3–5), with poor outcome as the positive class, as in the Challenge.^10,27^ Clinical predictors were the arrest characteristics available in I-CARE: age, sex, time to ROSC, out-of-hospital versus in-hospital arrest, shockable initial rhythm and targeted temperature management (33 °C or 36 °C). Neurological examination, biomarkers, evoked potentials and sedation are not recorded in the database. Missing clinical values were imputed with the median of the development data; time to ROSC was missing for 304 of 607 training patients.

### EEG data

I-CARE stores continuous EEG as one file per recording hour, indexed from ROSC, at the sampling rate of each site. For each recording hour we used the last 5 minutes, retrieved by byte-range access and verified against the source files (Supplementary Methods S2). Signals were re-referenced to the 18-channel longitudinal bipolar montage. Eight-second windows were rejected if any sample was missing or if more than 30% of channels were flat (standard deviation <0.5 µV) or saturated (peak-to-peak amplitude >1,000 µV). Up to 30 accepted windows, spread evenly across the clip, were retained per hour; clips shorter than 40 s were excluded.

### Feature sets

#### UBM representation

Each accepted window was passed through the publicly released base encoder (12 layers, width 768, 85 million parameters; checkpoint v0.1, trained on a subset of the pretraining studies) with the preprocessing used in pretraining (resampling to 200 Hz, band-pass 0.1–75 Hz, notch filters at 50 and 60 Hz, per-channel robust scaling clipped at ±20). Bipolar channels were positioned at the midpoint of their two electrodes. The model weights were not modified. Token embeddings were averaged within a window and windows within an hour, giving one 768-dimensional vector per recording hour. No EEG pretraining dataset listed in the released configuration is I-CARE or another Brain Data Science Platform dataset; the list includes the Temple University Hospital EEG corpus and unlabelled sleep recordings from one I-CARE hospital, so overlap of individuals, but not of recordings, cannot be excluded.^23^

#### Conventional qEEG

On the same accepted windows we computed 18 features per hour describing the background properties used in prognostication: relative band power, total power, suppression, spectral edge frequency, spectral entropy, amplitude variability, complexity, asymmetry, interchannel correlation and power variability (Supplementary Methods S1).

#### Temporal aggregation

For a target time H (12, 24, 48 or 72 h after ROSC), only recording hours with index ≤H were used. Three aggregations were considered: the most recent hour (LAST), the mean over all available hours (MEAN), and their concatenation. A patient was included at time H if at least one hour of usable EEG was available by H; patients without usable EEG at H were excluded from that time point only, and EEG values were never imputed.

### Model development and selection

Five predictor sets were compared: clinical variables, qEEG, UBM, and qEEG or UBM plus clinical variables. For each set we considered two read-outs: L2-penalised logistic regression with the penalty chosen by fivefold cross-validation within the training data, and histogram gradient boosting with fixed hyper-parameters (depth 3, learning rate 0.05, 300 iterations). For every predictor set, the aggregation and read-out with the highest mean validation area under the receiver operating characteristic curve (AUROC) across the four time points was selected by a rule fixed in advance. The selected configurations were then refitted on training and validation data combined (n=714) and applied once to the test set.

### Statistical analysis

The primary endpoint was the test-set AUROC of UBM plus clinical variables compared with qEEG plus clinical variables at 72 h, the time point emphasised by guidelines and used for the Challenge ranking.^2,10^ Confidence intervals were obtained by patient-level bootstrap (2,000 resamples); paired differences were evaluated with the bootstrap and with DeLong’s test.^28^ DeLong P values for this contrast at the four time points were adjusted with the Holm method; the primary bootstrap P value is reported unadjusted. We also report the official Challenge score: the sensitivity for poor outcome at the threshold that maximises sensitivity while keeping the false-positive rate ≤5% within each hospital, pooled across hospitals.^10^ Because this score sets thresholds on the evaluation data, we additionally fixed such a threshold in out-of-fold development predictions and report the resulting test sensitivity and false-positive rate with exact 95% CIs. Calibration was assessed by the calibration intercept and slope and the Brier score,^29^ and clinical utility by decision curve analysis.^30^

Pre-specified robustness analyses comprised leave-one-hospital-out validation within the development data, a negative control in which training labels were permuted 100 times and the models scored on the validation set, re-analysis of test patients with usable EEG at all four time points, and descriptive subgroups; the last two used the frozen test predictions. Post hoc analyses examined (i) qEEG plus clinical variables refitted with the logistic read-out; (ii) restriction to patients whose most recent usable EEG lay within 6 h of the target time; (iii) a development threshold giving no false positives; (iv) a model using only the timing and number of usable recording hours; and (v) accepted windows by outcome. Software is listed in Supplementary Methods S1.

### Ethics

De-identified data were obtained from the Brain Data Science Platform under a credentialed data use agreement; data collection was approved by the contributing hospitals’ institutional review boards,^9^ and separate local approval was not required.

## Results

### Patients and EEG

All 1,020 patients were included (training 607, validation 107, test 306; Table 1, Fig. 1); two had no usable EEG within 72 h. Poor outcome occurred in 651 patients (63.8%) overall and in 202 of 306 (66.0%) in the test set. The number of test patients with usable EEG increased from 114 at 12 h to 230 at 24 h, 289 at 48 h and 306 at 72 h. The most recent usable hour preceded the target time by more than 6 h in 13 test patients at 24 h, 50 at 48 h and 138 (45%) at 72 h. The test set included the hospital without development data (hospital C, 151 patients), fewer shockable rhythms (40.7% vs 51.6%) and almost exclusively 33 °C targeted temperature management.

**Fig. 1.**
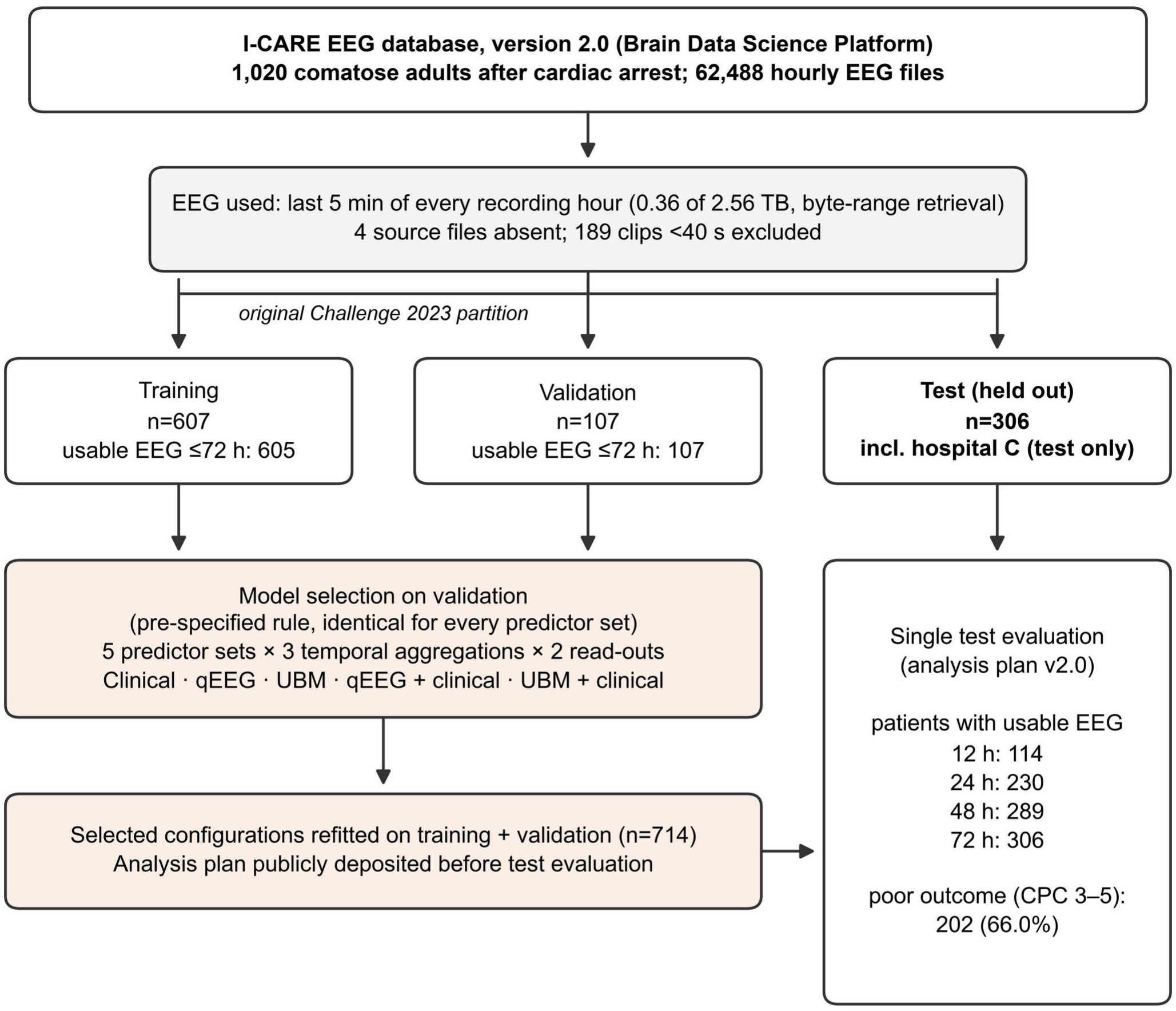
Study flow. All 1,020 patients in the International Cardiac Arrest Research (I-CARE) database version 2.0 were included in the original PhysioNet Challenge 2023 partition. The last 5 minutes of every recording hour were used. Model configurations were selected on the validation set by a rule fixed in advance, refitted on the combined development data and applied once (analysis plan version 2.0) to the held-out test set, which includes one hospital (C) that contributed no development data. Numbers in the test box give patients with usable EEG recorded up to each time point after return of spontaneous circulation (ROSC). CPC, Cerebral Performance Category.

**Table 1.** Patient characteristics.

| **Characteristic** | **Training (n=607)** | **Validation (n=107)** | **Test (n=306)** |
|---|---|---|---|
| Age, years | 63 (52–72) [missing 1] | 61 (53–71) | 60 (50–72) |
| Male sex | 417 (69.0) [n=604] | 76 (71.7) [n=106] | 201 (65.7) |
| Time to ROSC, min | 19 (10–30) [missing 304] | 18 (11–30) [missing 48] | 17 (10–30) [missing 79] |
| Out-of-hospital arrest | 442 (78.1) [n=566] | 75 (76.5) [n=98] | 233 (82.9) [n=281] |
| Shockable rhythm | 297 (51.7) [n=575] | 50 (51.0) [n=98] | 122 (40.7) [n=300] |
| TTM 33 °C | 448 (88.0) [n=509] | 86 (89.6) [n=96] | 253 (96.6) [n=262] |
| TTM 36 °C | 61 (12.0) [n=509] | 10 (10.4) [n=96] | 9 (3.4) [n=262] |
| Hospitals | A:261, B:120, D:83, E:74, F:69 | A:45, B:20, D:18, E:16, F:8 | A:67, B:29, C:151, D:25, E:22, F:12 |
| Usable EEG hours ≤72 h, median (IQR) | 46 (26–59) | 46 (26–62) | 44 (25–55) |
| Poor outcome (CPC 3–5) | 382 (62.9) | 67 (62.6) | 202 (66.0) |
| CPC 1/2/3/4/5 | 181/44/20/9/353 | 31/9/3/1/63 | 88/16/8/7/187 |
| EEG available by 12/24/48/72 h | 312/523/593/605 | 48/88/101/107 | 114/230/289/306 |

Values are median (IQR) or n (%); [n=…] gives the number with non-missing data. Hospital codes as released. CPC, Cerebral Performance Category; EEG, electroencephalography; IQR, interquartile range; ROSC, return of spontaneous circulation; TTM, targeted temperature management.

### Model selection

Averaging over all available hours was selected for every EEG-based set, and logistic regression for every set except qEEG plus clinical variables, for which gradient boosting was selected by a margin of 0.004 in mean validation AUROC (Supplementary Table S2).

### Primary endpoint

At 72 h, the test AUROC was 0.893 (95% CI 0.856–0.925) for UBM plus clinical variables and 0.859 (0.817–0.897) for qEEG plus clinical variables (Table 2, Fig. 2). The difference of 0.034 was not statistically significant (bootstrap 95% CI −0.005 to 0.074, P=0.092; DeLong P=0.104; Holm-adjusted P=0.21; Supplementary Table S3). The primary hypothesis was therefore not confirmed.

**Fig. 2.**
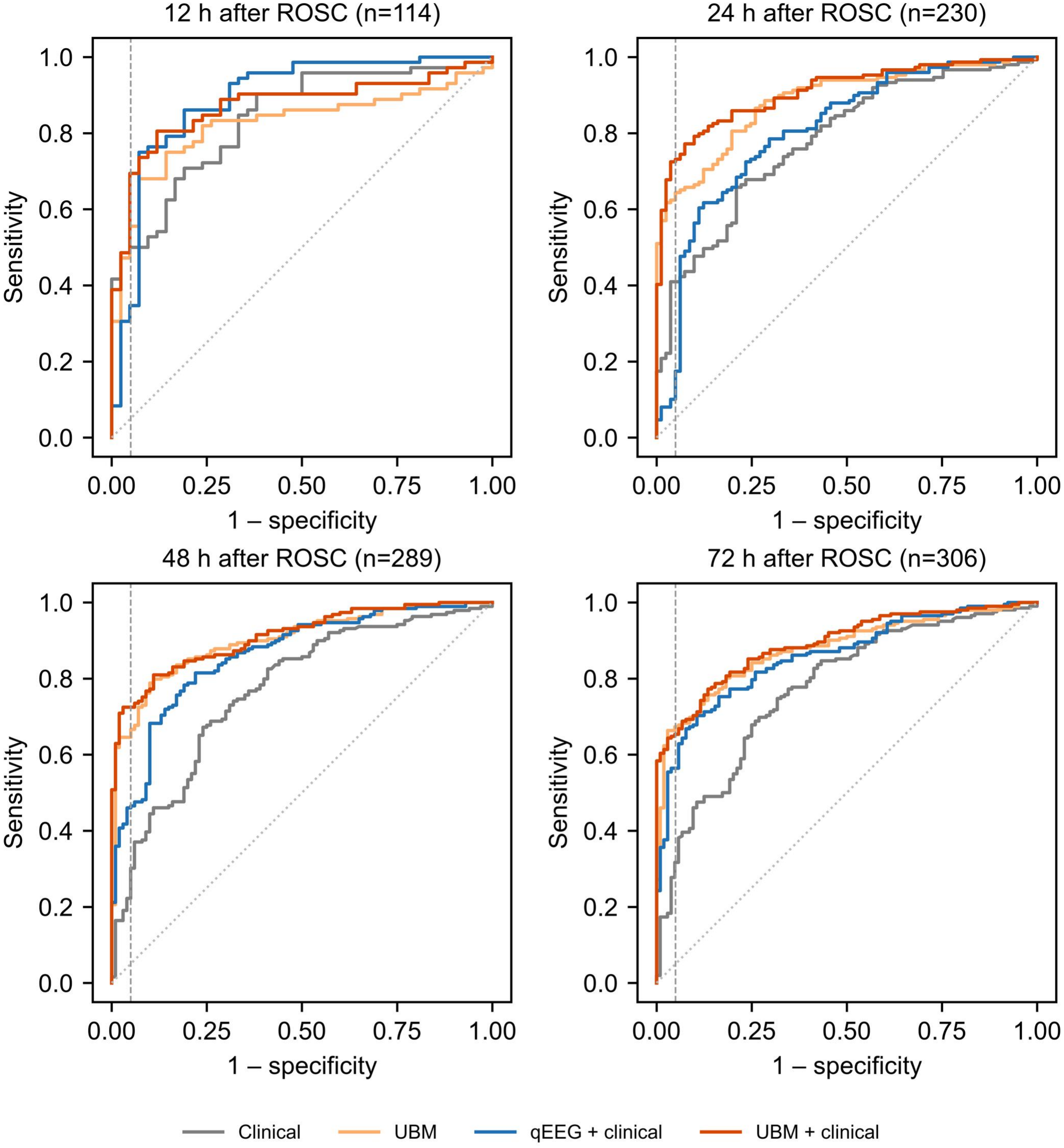
Receiver operating characteristic curves on the test set at 12, 24, 48 and 72 h after ROSC. Curves are shown for clinical variables alone, the Universal Brain Model (UBM) representation alone, quantitative EEG (qEEG) plus clinical variables and UBM plus clinical variables. The vertical dashed line marks a false-positive rate of 5%. Panel titles give the number of test patients with usable EEG at each time point.

**Table 2.** Discrimination, Challenge score and fixed-threshold performance on the test set.

| **Hours (n; poor)** | **Predictors** | **AUROC (95% CI)** | **Challenge score** | **Sensitivity at development threshold, % (95% CI)** | **False positives, n (FPR %, 95% CI)** | **Brier** |
|---|---|---|---|---|---|---|
| 12 h (114; 72) | Clinical | 0.837 (0.758–0.905) | 0.514 | 50.0 (38.0–62.0) | 4 (9.5; 2.7–22.6) | 0.163 |
| 12 h (114; 72) | qEEG | 0.787 (0.702–0.870) | 0.569 | 20.8 (12.2–32.0) | 0 (0.0; 0.0–8.4) | 0.183 |
| 12 h (114; 72) | UBM | 0.824 (0.740–0.897) | 0.625 | 47.2 (35.3–59.3) | 2 (4.8; 0.6–16.2) | 0.172 |
| 12 h (114; 72) | qEEG + clinical | 0.890 (0.815–0.951) | 0.569 | 36.1 (25.1–48.3) | 3 (7.1; 1.5–19.5) | 0.122 |
| 12 h (114; 72) | UBM + clinical | 0.871 (0.795–0.934) | 0.667 | 34.7 (23.9–46.9) | 0 (0.0; 0.0–8.4) | 0.140 |
| 24 h (230; 149) | Clinical | 0.781 (0.720–0.838) | 0.389 | 19.5 (13.4–26.7) | 1 (1.2; 0.0–6.7) | 0.183 |
| 24 h (230; 149) | qEEG | 0.830 (0.777–0.883) | 0.503 | 42.3 (34.2–50.6) | 3 (3.7; 0.8–10.4) | 0.159 |
| 24 h (230; 149) | UBM | 0.886 (0.844–0.925) | 0.718 | 55.0 (46.7–63.2) | 1 (1.2; 0.0–6.7) | 0.132 |
| 24 h (230; 149) | qEEG + clinical | 0.807 (0.747–0.867) | 0.315 | 44.3 (36.2–52.7) | 5 (6.2; 2.0–13.8) | 0.178 |
| 24 h (230; 149) | UBM + clinical | 0.908 (0.870–0.944) | 0.765 | 60.4 (52.1–68.3) | 2 (2.5; 0.3–8.6) | 0.120 |
| 48 h (289; 189) | Clinical | 0.768 (0.711–0.823) | 0.349 | 32.3 (25.7–39.4) | 6 (6.0; 2.2–12.6) | 0.183 |
| 48 h (289; 189) | qEEG | 0.858 (0.813–0.900) | 0.656 | 46.6 (39.3–53.9) | 1 (1.0; 0.0–5.4) | 0.148 |
| 48 h (289; 189) | UBM | 0.900 (0.864–0.932) | 0.730 | 55.0 (47.6–62.3) | 1 (1.0; 0.0–5.4) | 0.122 |
| 48 h (289; 189) | qEEG + clinical | 0.862 (0.816–0.903) | 0.561 | 40.7 (33.7–48.1) | 2 (2.0; 0.2–7.0) | 0.146 |
| 48 h (289; 189) | UBM + clinical | 0.910 (0.877–0.941) | 0.767 | 60.3 (53.0–67.3) | 1 (1.0; 0.0–5.4) | 0.116 |
| 72 h (306; 202) | Clinical | 0.773 (0.718–0.825) | 0.347 | 32.7 (26.3–39.6) | 6 (5.8; 2.1–12.1) | 0.181 |
| 72 h (306; 202) | qEEG | 0.859 (0.816–0.897) | 0.624 | 40.1 (33.3–47.2) | 1 (1.0; 0.0–5.2) | 0.150 |
| 72 h (306; 202) | UBM | 0.878 (0.837–0.914) | 0.703 | 57.4 (50.3–64.3) | 2 (1.9; 0.2–6.8) | 0.134 |
| 72 h (306; 202) | qEEG + clinical | 0.859 (0.817–0.897) | 0.639 | 51.5 (44.4–58.6) | 3 (2.9; 0.6–8.2) | 0.150 |
| 72 h (306; 202) | UBM + clinical | 0.893 (0.856–0.925) | 0.683 | 62.4 (55.3–69.1) | 3 (2.9; 0.6–8.2) | 0.128 |

AUROC, area under the receiver operating characteristic curve; CI, confidence interval; FPR, false-positive rate; qEEG, quantitative electroencephalography; UBM, Universal Brain Model. Challenge score: official PhysioNet Challenge 2023 metric, the sensitivity at the threshold that maximises sensitivity with FPR ≤5% within each hospital, pooled across hospitals. Development threshold: the threshold that maximises sensitivity with FPR ≤5% in out-of-fold development predictions, applied unchanged to the test set; exact (Clopper–Pearson) 95% CIs.

### Secondary endpoints

The same comparison favoured UBM plus clinical variables at 24 h (ΔAUROC 0.101, 95% CI 0.048–0.157; Holm-adjusted P<0.001) and at 48 h (ΔAUROC 0.049, 0.010–0.090; Holm-adjusted P=0.045), but not at 12 h (ΔAUROC −0.019, −0.100 to 0.060; Holm-adjusted P=0.63; Fig. 3). At 24 h the selected qEEG comparator discriminated less well than qEEG alone (0.807 vs 0.830). Without clinical variables, UBM features discriminated better than qEEG features at 24 h (0.886 vs 0.830, unadjusted DeLong P=0.014) and 48 h (0.900 vs 0.858, P=0.018), but not at 72 h (0.878 vs 0.859, P=0.29). Adding UBM to clinical variables increased the AUROC by 0.12–0.14 at 24–72 h (all P<0.001).

**Fig. 3.**
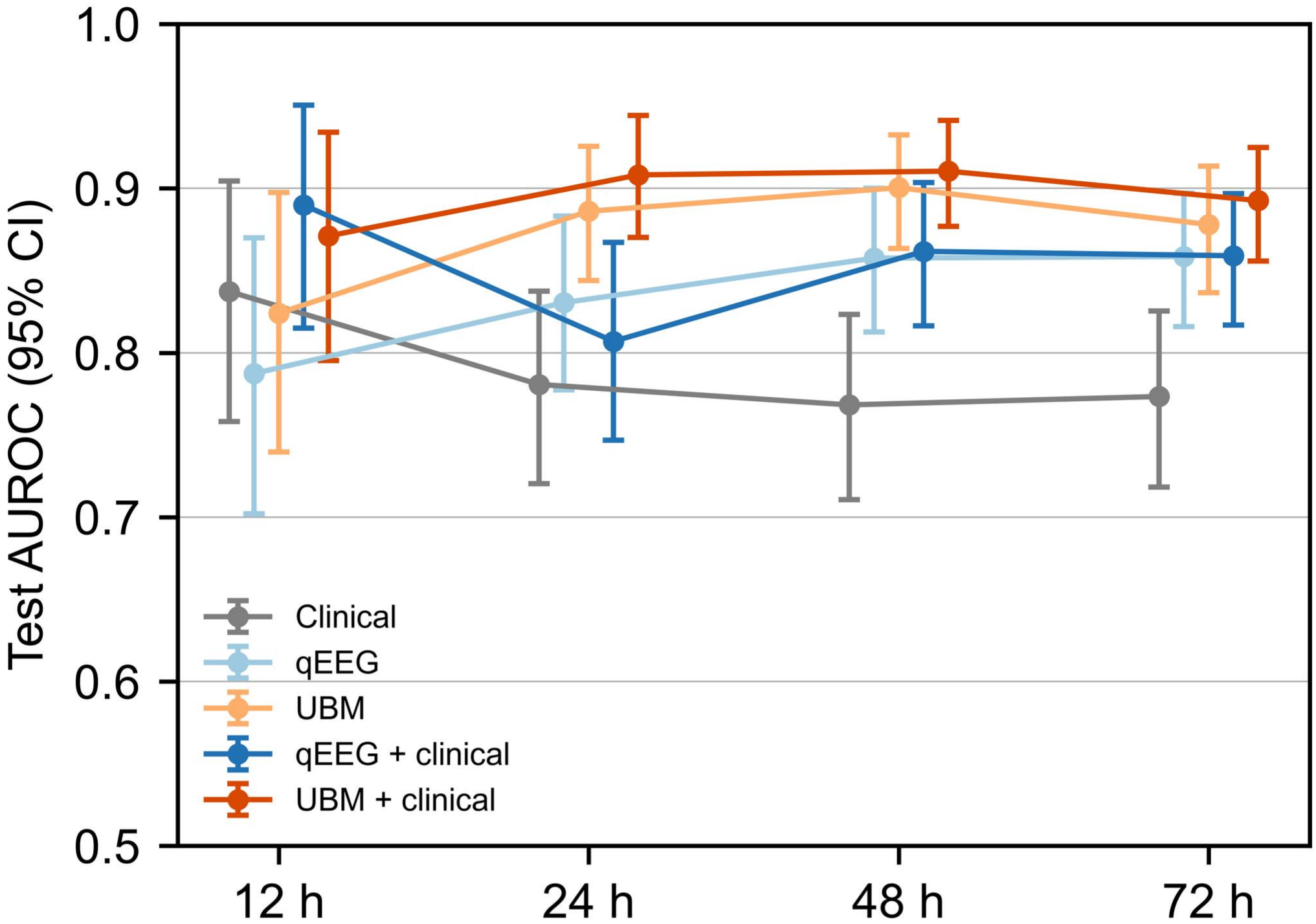
Test-set area under the receiver operating characteristic curve (AUROC) by time after ROSC. Points are AUROCs and error bars 95% confidence intervals from 2,000 patient-level bootstrap resamples for the five predictor sets. Points are offset horizontally for legibility. The pre-specified primary comparison is UBM plus clinical variables versus qEEG plus clinical variables at 72 h.

At the development threshold, UBM plus clinical variables identified 62.4% (95% CI 55.3–69.1%) of test patients with poor outcome at 72 h, with 3 false positives among 104 patients with good outcome (2.9%, 0.6–8.2%); the corresponding values were 51.5% with 3 false positives for qEEG plus clinical variables and 32.7% with 6 false positives (5.8%) for clinical variables alone (Table 2). At 24 h they were 60.4% (52.1–68.3%) with 2 false positives (2.5%, 0.3–8.6%) for UBM plus clinical variables and 44.3% with 5 false positives (6.2%) for qEEG plus clinical variables. The official Challenge score at 72 h was 0.683, 0.639 and 0.347, respectively.

UBM plus clinical variables was well calibrated at 72 h (calibration intercept 0.05, slope 0.97, Brier score 0.128), whereas the qEEG-based model was overconfident (slope 0.81, Brier 0.150) and the clinical model underconfident (slope 1.28, Brier 0.181; Fig. 4). In decision curve analysis, UBM plus clinical variables had higher net benefit than the other combined and clinical models at threshold probabilities from 0.50 to 0.98 (0.38 vs 0.21 for qEEG plus clinical variables at 0.90); at 0.99 the qEEG-based model was higher.

**Fig. 4.**
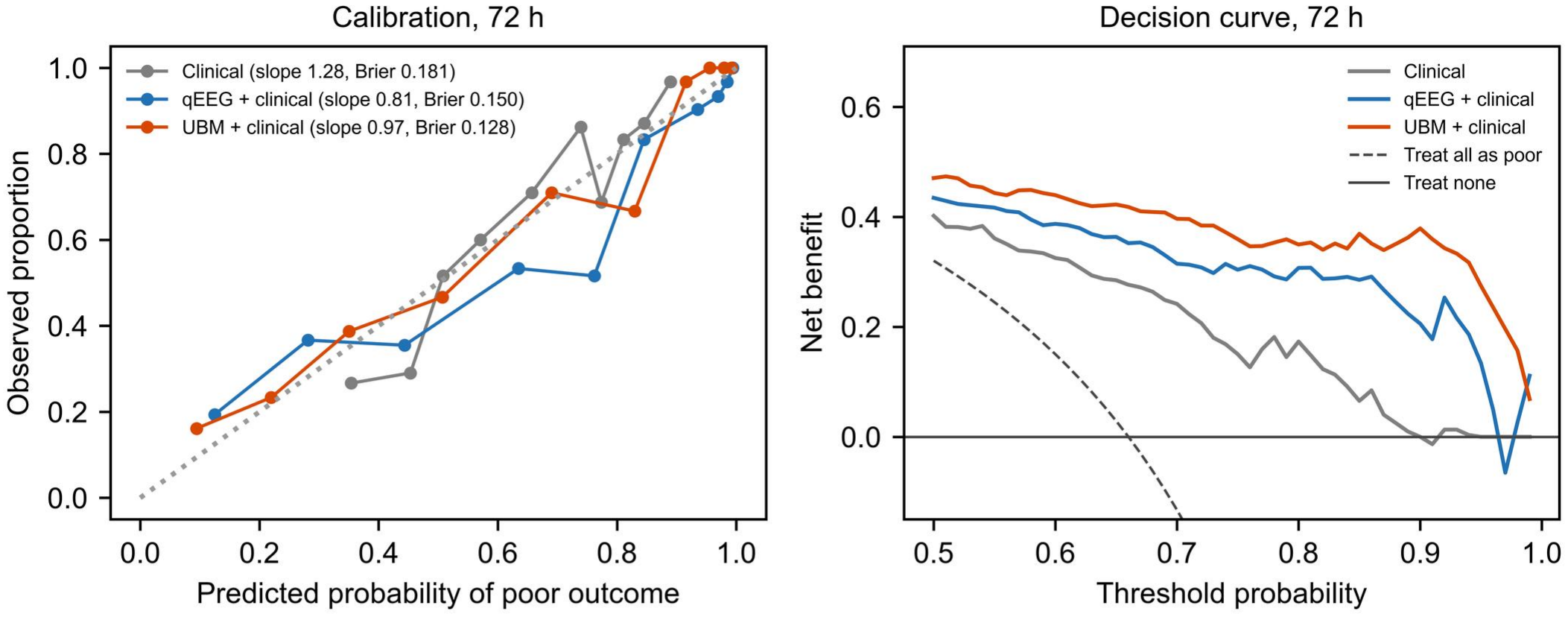
Calibration and decision curves at 72 h on the test set. Left: observed proportion of poor outcome against predicted probability in deciles of predicted risk, with calibration slope and Brier score in the legend; the dotted line marks perfect calibration. Right: net benefit across threshold probabilities 0.50–0.99 for classifying a patient as having poor outcome, compared with classifying all or no patients as such; shown for model comparison only. qEEG, quantitative electroencephalography; UBM, Universal Brain Model.

### Robustness and post hoc analyses

In leave-one-hospital-out validation, UBM plus clinical variables outperformed clinical variables alone in four of five held-out hospitals at 72 h (AUROC 0.843–0.951 vs 0.665–0.766) but not in hospital B (0.662 vs 0.727; Supplementary Table S4). With permuted labels the mean validation AUROC was 0.504. In the 114 test patients with usable EEG at every time point (by construction, the 12-h cohort), AUROCs at 24 and 72 h were 0.947 and 0.939 for UBM plus clinical variables and 0.876 and 0.910 for qEEG plus clinical variables (Supplementary Table S5). In hospital C, which contributed no development data, AUROCs at 72 h were 0.896 and 0.852; in three small hospital subsets (12–25 patients) the qEEG-based model had the higher point estimate (Supplementary Table S6).

With the logistic read-out, qEEG plus clinical variables reached 0.861, 0.869 and 0.878 at 24, 48 and 72 h; the differences from UBM plus clinical variables were 0.047 (unadjusted P=0.012), 0.041 (P=0.015) and 0.014 (P=0.42). Restricted to patients with usable EEG within 6 h of the target time, the differences were 0.101 at 24 h (n=217, P<0.001), 0.056 at 48 h (n=239, P=0.012) and 0.019 at 72 h (n=168, P=0.43). Development thresholds giving no false positives identified 0–3 test patients with poor outcome for UBM plus clinical variables and 0–18 for qEEG plus clinical variables, the latter with 4 false positives at 24 h. A model of recording timing alone reached AUROCs of 0.55–0.62 and did not improve on clinical variables, and the number of accepted windows per hour was similar in both outcome groups (Supplementary Table S7).

The UBM-only prediction at 72 h correlated most with spectral edge frequency (Spearman ρ 0.50), kurtosis, relative beta power and spectral entropy (each 0.45); the qEEG features jointly explained 42% of its rank variance (cross-validated R²).

## Discussion

On the held-out I-CARE test set, frozen foundation-model representations with clinical variables reached an AUROC of 0.89 at 72 h, not significantly better than an equally tuned model built on conventional qEEG features; the primary hypothesis was not confirmed. Secondary analyses favoured the foundation-model representation at 24 and 48 h. Part of the 24-h difference reflected a weak comparator: the gradient-boosting model selected by a negligible validation margin performed worse than qEEG alone, and with a logistic comparator the difference halved to 0.047. A difference of similar size remained between the EEG-only models (0.056), so an earlier advantage is plausible but not established.

The 72-h result should be read with the structure of the data in mind. In almost half of the test patients the most recent usable EEG ended more than 6 h before 72 h, for example after death, withdrawal of treatment or improvement, so a “72-h” prediction largely summarises earlier recording; 91 of these 138 patients had a poor outcome. Restricted to patients still monitored near 72 h, the difference between representations was 0.019. A recording-timing model discriminated poorly, arguing against the representation encoding recording duration, but informative truncation cannot be excluded.

The threshold results set clear limits on clinical use. A false-positive rate of 2.9% has a 95% CI extending to 8.2%, higher and less precise than is expected of indicators used for prognostication,^2,4^ and thresholds giving no false positives in development identified few test patients or did not transfer. The 5% criterion of the Challenge is therefore a benchmark rather than a clinical standard. These models are research tools that should not inform withdrawal of life-sustaining treatment; any future use would sit within guideline-based multimodal assessment at or after 72 h, once confounders such as sedation are excluded.^2^ Decision curves are shown for comparison of models, not to support treatment limitation.

Our 72-h Challenge score (0.683) was lower than those of the three leading Challenge entries (0.718–0.792).^11–13^ Direct comparison is not possible: those teams had no validation labels and were scored by the organisers, whereas our models used training and validation data and were scored by ourselves. An expert-label-trained EEG manifold reached a cross-validated AUROC of 0.83 for CPC 1–2 versus 5 in I-CARE,^19^ and 0.86 for recovery versus death,^20^ and a two-stage embedding predicted survival when patient-level separation was enforced.^31^ The present study adds a self-supervised general-purpose model evaluated on the official partition against a comparator specified in a publicly deposited plan.

The UBM prediction of poor outcome rose with spectral edge frequency, beta power and spectral entropy; in a suppressed background such high-frequency content may be partly non-cerebral. What the remaining variance encodes cannot be determined here.

There are further limitations. First, a simpler configuration had been evaluated on the test set before the present plan was written (Supplementary Table S8); although the changes in the plan were not chosen on the basis of its results, this cannot be verified independently, and all findings need confirmation in an independent cohort. Second, sampling five minutes per hour discards intermittent patterns and reactivity, and the flat-channel rule may have excluded some isoelectric recordings. Third, performance varied between hospitals, and confidence intervals ignored clustering. Fourth, outcome was assessed by telephone or chart review after decisions on withdrawal of treatment had been made partly on the basis of EEG, which introduces self-fulfilling prophecy bias;^32^ most poor outcomes were deaths. Fifth, the clinical model contained arrest characteristics only, with frequent missing time to ROSC, so gains over it do not represent gains over multimodal assessment. Sixth, I-CARE comprises academic centres with continuous EEG, and checkpoint v0.1 used part of the pretraining data.

In conclusion, frozen foundation-model representations with clinical variables predicted poor outcome after cardiac arrest with high discrimination and good calibration but did not significantly outperform conventional qEEG at 72 h. Their possible advantage at 24–48 h requires external validation, and false-positive rates preclude their use in decisions to limit treatment.

## Declarations

## Ethics approval

This study analysed de-identified data released by the Brain Data Science Platform under the BDSP Credentialed Health Data Use Agreement. Collection of the I-CARE data was approved by the institutional review boards of the contributing hospitals (Beth Israel Deaconess Medical Center 2015P000004; Mass General Brigham 2013P001024; Yale 111009342; Medical Research Ethics Committee Twente K12-01; Erasme Hospital P2014/119), which waived informed consent for data obtained during routine care.^24^ Because only publicly available, de-identified data were analysed under a data use agreement, separate local institutional review board approval was not required.

## Data availability

I-CARE is available to credentialed users from the Brain Data Science Platform (doi:10.60508/2xr5-3368); the data use agreement does not permit redistribution. The UBM weights are available from Hugging Face (facebook/universal-brain-base, CC BY-NC 4.0). The statistical analysis plan and the analysis code were deposited at Zenodo before the test evaluation reported here (version 1, doi:10.5281/zenodo.25095296); the scripts for the post-evaluation tables and the aggregate results are in version 2 of the same record (doi:10.5281/zenodo.25109752; all versions: doi:10.5281/zenodo.25095295).

## CRediT author statement

Peng Chan Huang: Conceptualization, Methodology, Software, Formal analysis, Data curation, Visualization, Writing – original draft, Writing – review & editing, Project administration.

## Declaration of generative AI and AI-assisted technologies in the manuscript preparation process

During the preparation of this work the author used Claude (Anthropic) to write and test analysis and plotting code, search for and verify references, draft and edit the manuscript text, and simulate pre-submission peer review. The tool was not used to create or alter data. After using this tool, the author reviewed and edited the content as needed and takes full responsibility for the content of the published article.

## Acknowledgements

None.

