## Supplementary Material (Supplementary Methods and Tables S1-S8) for "Frozen brain foundation model representations versus quantitative electroencephalography for predicting neurological outcome after cardiac arrest"


Peng Chan Huang


#### Supplementary Methods S1. Analysis plan, prior look at the test set, and deviations

**Analysis plan.** The statistical analysis plan (version 2.0) was finalised on 11 December 2026 at 22:00 (Taipei time), before any feature used in this report (all-hour UBM embeddings and the extended qEEG set) was computed (SHA-256 of the plan file 4E623F3E94C65D46216D84E8E03B5EC62024E2A44DB18F2DD8B9C709B8D6FA15). The plan and the complete analysis code were published at Zenodo (doi:10.5281/zenodo.25095296) on 11 December 2026 at 23:27; feature extraction was then still running and the test set had not been evaluated. Model selection was completed on training and validation data only; the selection file (SHA-256 85F7F2434895D9F74840B6887DDC876B5DA1EB91CCDF129976A07CAADDF81192) was written before the test-set result file existed. The test set was then evaluated once, on 12 December 2026 at 01:25.

**Prior look at the test set (version 1.0).** Earlier on 11 December 2026, before the present plan was written, a simpler configuration was evaluated once on the validation and test sets: the single most recent recording hour before each target time, six spectral band features as the conventional comparator, and L2-penalised logistic regression. Its test-set results are reported in Supplementary Table S8. Version 2.0 added all-hour aggregation, the extended 18-feature qEEG set, the gradient-boosting read-out and the selection rule; these were fixed in the plan and tuned on validation data only. They were not chosen on the basis of the version 1.0 test results, but because those results had been seen, this cannot be verified independently and is listed as a limitation.

**Deviations from the plan.**

1. The calibration plot used deciles of predicted risk instead of loess smoothing. Calibration intercept, slope and Brier score were computed as planned.

2. The plan did not state on which data the permuted-label negative control would be scored; it was scored on the validation set so that the test set remained untouched.

3. The planned comparison of the 5-minute clips with full-resolution recordings (plan item 8.6) was not performed because the full-resolution download had not finished at the time of submission.

4. The complete-case and subgroup analyses (plan items 8.2 and 8.4) were computed after the test evaluation from the frozen test predictions, without refitting or reselecting any model.

5. Decision curves were computed over threshold probabilities 0.50–0.99 as planned. The interpretation analysis (plan item 8.5) was computed on the frozen 72-h test predictions of the UBM-only model: Spearman correlations with each qEEG feature averaged over hours ≤72 h (the aggregation used by the models), and the fivefold cross-validated $R^2$ of a linear regression of the prediction's rank on all 18 features (median-imputed, standardised); an earlier draft had used the most recent hour.

**Post hoc analyses.** After the test evaluation, and prompted by pre-submission review, five analyses not specified in the plan were added (Supplementary Table S7): (i) qEEG plus clinical variables refitted with the logistic read-out and MEAN aggregation on the development data, because the selected gradient-boosting comparator was chosen by a validation margin of 0.004 and performed worse than qEEG alone at 24 h; (ii) restriction of the frozen test predictions to patients whose most recent usable EEG hour lay within 6 h of the target time; (iii) a development threshold giving no false positives in out-of-fold predictions, applied to the frozen test predictions; (iv) a logistic model of recording timing only (number of usable hours, first and most recent usable hour, gap to the target time), alone and with clinical variables; and (v) the number of usable hours and accepted windows by outcome. Exact (Clopper–Pearson) confidence intervals were added for sensitivity and false-positive rate at the development threshold. These analyses are exploratory.

**Quantitative EEG features.** For each accepted 8-s bipolar window: log relative power in the delta (0.5–4 Hz), theta (4–8 Hz), alpha (8–13 Hz) and beta (13–30 Hz) bands and log total power (0.5–30 Hz); the fraction of 0.5-s epochs with peak-to-peak amplitude below 5 µV and below 10 µV; 90% spectral edge frequency; normalised spectral entropy; log (theta+alpha)/delta power ratio; log standard deviation of amplitude; line length normalised by duration; Hjorth mobility and complexity; interhemispheric power asymmetry (brain symmetry index); mean absolute correlation between channels; and kurtosis. Features were averaged over channels and windows within an hour; the variability of total power between windows of the hour was the eighteenth feature.

**Pretraining data.** The EEG datasets of the released checkpoints were read from the model's configuration file (universal_brain/configs/eeg.yaml, version 0.1.1). None is I-CARE or another Brain Data Science Platform dataset; pretraining used no outcome labels. The list includes the Temple University Hospital EEG corpus and the unlabelled half of the PhysioNet/Computing in Cardiology Challenge 2018 sleep recordings from Massachusetts General Hospital, one of the I-CARE hospitals; overlap of individuals with I-CARE therefore cannot be excluded, although the recordings differ. Such overlap cannot leak outcome labels but could in principle favour embeddings of that hospital's patients.

**Software.** Python 3.12.10, scikit-learn 1.10.0, NumPy 2.5.5, SciPy 1.18.1, MNE-Python 1.13.2, PyTorch 2.14.1 (CUDA 13.0) and universal-brain 0.1.1 (weights facebook/universal-brain-base, checkpoint v0.1, Hugging Face revision dacd78fe5461a94a094c3fbba84858eff74de3a7; SHA-256 of model.safetensors

43ff00ec3aa96ea2756def8be94512de01d24df99c53ed02903253e7ef3aad83). The Challenge score was re-implemented from its published definition (per-hospital threshold maximising sensitivity with false-positive rate ≤5%, true positives and false negatives pooled across hospitals); the official evaluation code was not used. Because flash variable-length attention is not available for PyTorch on Windows, the package's built-in scaled-dot-product attention path was used; the two paths are mathematically equivalent. Random seeds were fixed at 0.

**Positive control of the pipeline.** Before I-CARE was analysed, the embedding pipeline was tested on a public eyes-open versus eyes-closed recording set (EEG Motor Movement/Imagery dataset, 30 participants, subject-grouped fivefold cross-validation). A linear read-out of frozen UBM embeddings reached a balanced accuracy of 0.900 with an 18-channel bipolar montage and 0.902 with 19 referential channels, against 0.512 with permuted labels, confirming that the bipolar representation used here does not degrade the embedding.

### Supplementary Methods S2. Retrieval and verification of EEG clips

I-CARE version 2.0 stores each recording hour as a WFDB record (MATLAB version 4 file with a 24-byte header) in which samples of all channels are interleaved in time order. Because the byte offset of any sample can therefore be computed from the header, the last 5 minutes of every hourly file were retrieved with HTTP byte-range requests, and the record header was rewritten with the new number of samples and start time. This reduced the volume to be transferred from 2.56 TB (62,488 EEG files) to 0.36 TB.

Verification comprised three steps.

1. All 62,488 clips were decoded with the WFDB reader; none failed. The median clip duration was 300 s. In 189 clips (0.3%) the source hour itself was shorter than 40 s; these were excluded because the 0.1-Hz high-pass filter of the UBM preprocessing requires at least 33 s of signal.

2. In a sample of complete hourly files, the retrieved clip was identical, sample by sample and in both digital and physical units, to the final 5 minutes of the full file (9 of 9 files); a control shifted by one sample was not identical.

3. Four hourly EEG files listed in the dataset index (patient 0647, hours 110–113) were absent from the source; these hours lie outside the 72-h analysis window.

Signals were converted to physical units with the per-channel gain of each file (gains differ between files), re-referenced from the 19 recorded referential channels to the 18-channel longitudinal bipolar montage, and passed to the artefact screen described in the main text.

### Supplementary Table S1. TRIPOD+AI checklist

| Section | Item | Description (abbreviated) | Location in manuscript |
| --- | --- | --- | --- |
| Title | 1 | Identify the study as developing or evaluating a prediction model, the target population and outcome | Title |
| Abstract | 2 | Structured summary (TRIPOD+AI for Abstracts) | Abstract |
| Introduction – background | 3a | Healthcare context and rationale | Introduction, paragraphs 1–2 |
| | 3b | Target population and intended use of the model | Introduction, paragraph 4; Discussion, limitations |
| | 3c | Known health inequalities between groups | Not addressed; subgroups reported in Supplementary Table S6 |
| Objectives | 4 | Study objectives, development and/or validation | Introduction, final paragraph |
| Methods – data | 5a | Sources of data and rationale | Methods, Study design and data source |
| | 5b | Dates of data collection | Ref. 9 (I-CARE descriptor); Methods, Study design |
| Participants | 6a | Study setting and centres | Methods, Study design; Participants |
| | 6b | Eligibility criteria | Methods, Participants and outcome; EEG data |
| | 6c | Treatments received | Table 1 (targeted temperature management) |
| Data preparation | 7 | Data preprocessing and quality checks | Methods, EEG data; Supplementary Methods S2 |
| Outcome | 8a | Outcome definition and time horizon | Methods, Participants and outcome |
| | 8b | Qualifications of outcome assessors and blinding | Methods, Participants and outcome (ref. 24) |
| | 8c | Consistency of outcome assessment across groups | Methods, Participants and outcome |
| Predictors | 9a | Choice of initial predictors | Methods, Feature sets |
| | 9b | Definition and measurement of predictors | Methods, Feature sets; Supplementary Methods S2 |
| | 9c | Qualifications of predictor assessors | Not applicable: automated features |
| Sample size | 10 | Study size and how it was arrived at | Fixed by the database; 202 events and 104 non-events in the test set give a 95% CI half-width of about 0.035 for an AUROC near 0.89 (Table 2) |
| Missing data | 11 | Handling of missing data | Methods, Participants and outcome; Feature sets (temporal aggregation) |
| Analytical methods | 12a | How data were used (development, evaluation) | Methods, Study design; Model development and selection; Fig. 1; Supplementary Methods S1 |
| | 12b | Partitioning of data | Methods, Study design (original Challenge partition) |
| | 12c | Predictor handling | Methods, Feature sets |
| | 12d | Model type, building, hyper-parameter tuning, internal validation | Methods, Model development and selection; Supplementary Table S2 |
| | 12e | Heterogeneity across clusters | Methods, Statistical analysis (leave-one-hospital-out) |
| | 12f | Performance measures and model comparisons | Methods, Statistical analysis |
| | 12g | Model updating | Not applicable |
| Class imbalance | 13 | Methods for class imbalance | None applied; calibration reported (Methods, Statistical analysis) |
| Fairness | 14 | Approaches to address model fairness | Descriptive subgroups (Supplementary Table S6) |
| Model output | 15 | Model output and threshold | Methods, Statistical analysis (probability; fixed development threshold); Supplementary Table S7 |
| Training vs evaluation | 16 | Differences between | Results, Patients and EEG; |

| | | | |
|---|---|---|---|
| | | development and evaluation data | Table 1 |
| Ethical approval | 17 | Ethics committee and consent | Methods, Ethics; Declarations |
| Open science | 18a | Funding | Declarations |
| | 18b | Conflicts of interest | Declarations |
| | 18c | Protocol | Supplementary Methods S1 (doi:10.5281/zenodo.25095296) |
| | 18d | Registration | Analysis plan publicly deposited before the reported test evaluation (Supplementary Methods S1); not registered; an earlier configuration had been evaluated on the test set (Supplementary Table S8) |
| | 18e | Data sharing | Data availability statement |
| | 18f | Code sharing | Data availability statement |
| Patient and public involvement | 19 | Details of involvement | None |
| Results – participants | 20a | Flow of participants | Fig. 1; Results, Patients and EEG |
| | 20b | Characteristics of participants | Table 1 |
| | 20c | Comparison of development and evaluation distributions | Table 1; Results, Patients and EEG |
| Model development | 21 | Number of participants and outcome events | Table 1; Table 2 |
| Model specification | 22 | Full model details | Methods; Supplementary Table S2; code (Zenodo) |
| Model performance | 23a | Performance estimates with confidence intervals | Table 2; Figs 2–4; Supplementary Table S3 |
| | 23b | Heterogeneity across clusters and subgroups | Supplementary Tables S4 and S6 |
| Model updating | 24 | Results of updating | Not applicable |
| Discussion – interpretation | 25 | Overall interpretation and fairness | Discussion |
| Limitations | 26 | Limitations, including non-representative data | Discussion, limitations |
| Usability | 27a | Handling of poor-quality or unavailable input data | Methods, EEG data (artefact screen; exclusion at each time point) |
| | 27b | Required user interaction and expertise | Not applicable: research model, not for clinical use (Discussion) |
| | 27c | Next steps and generalisability | Discussion, final paragraphs |

### Supplementary Table S2. Configurations selected on validation (pre-specified rule)

| Predictors | Aggregation | Read-out | Validation AUROC 12 / 24 / 48 / 72 h | Mean | Runner-up (mean) |
| --- | --- | --- | --- | --- | --- |
| Clinical | LAST | Logistic regression | 0.704 / 0.731 / 0.739 / 0.744 | 0.729 | LAST, boosting (0.688) |
| qEEG | MEAN | Logistic regression | 0.788 / 0.784 / 0.797 / 0.757 | 0.781 | LAST+MEAN, boosting (0.775) |
| UBM | MEAN | Logistic regression | 0.869 / 0.825 / 0.830 / 0.848 | 0.843 | MEAN, boosting (0.837) |
| qEEG + clinical | MEAN | Gradient boosting | 0.811 / 0.846 / 0.813 / 0.812 | 0.821 | MEAN, logistic (0.817) |
| UBM + clinical | MEAN | Logistic regression | 0.886 / 0.862 / 0.880 / 0.860 | 0.872 | MEAN, boosting (0.863) |

### Supplementary Table S3. Paired comparisons on the test set

| Hours | Comparison | ΔAUROC | Bootstrap 95% CI | Bootstrap P | DeLong P | Holm-adjusted P |
|---|---|---|---|---|---|---|
| 12 h | UBM + clinical vs qEEG + clinical | −0.019 | −0.100 to 0.060 | 0.613 | 0.634 | 0.634 |
| 12 h | UBM + clinical vs Clinical | 0.034 | −0.056 to 0.124 | 0.473 | 0.462 | — |
| 12 h | UBM vs qEEG | 0.037 | −0.045 to 0.116 | 0.384 | 0.369 | — |
| 24 h | UBM + clinical vs qEEG + clinical | 0.101 | 0.048 to 0.157 | <0.001 | <0.001 | <0.001 |
| 24 h | UBM + clinical vs Clinical | 0.127 | 0.074 to 0.186 | <0.001 | <0.001 | — |
| 24 h | UBM vs qEEG | 0.056 | 0.013 to 0.102 | 0.009 | 0.014 | — |
| 48 h | UBM + clinical vs qEEG + clinical | 0.049 | 0.010 to 0.090 | 0.015 | 0.015 | 0.045 |
| 48 h | UBM + clinical vs Clinical | 0.142 | 0.089 to 0.200 | <0.001 | <0.001 | — |
| 48 h | UBM vs qEEG | 0.043 | 0.009 to 0.078 | 0.019 | 0.018 | — |
| 72 h | UBM + clinical vs qEEG + clinical | 0.034 | −0.005 to 0.074 | 0.092 | 0.104 | 0.209 |
| 72 h | UBM + clinical vs Clinical | 0.119 | 0.070 to 0.172 | <0.001 | <0.001 | — |
| 72 h | UBM vs qEEG | 0.019 | −0.015 to 0.056 | 0.331 | 0.293 | — |

Primary endpoint: UBM + clinical vs qEEG + clinical at 72 h. Holm adjustment across the four time points for that contrast only.

### Supplementary Table S4. Leave-one-hospital-out validation (development data)

| Held-out hospital | Hours | n | Clinical | qEEG + clinical | UBM + clinical |
|---|---|---|---|---|---|
| A | 24 h | 290 | 0.669 | 0.833 | 0.862 |
| A | 72 h | 306 | 0.665 | 0.818 | 0.873 |
| B | 24 h | 116 | 0.750 | 0.683 | 0.660 |
| B | 72 h | 139 | 0.727 | 0.666 | 0.662 |
| D | 24 h | 73 | 0.701 | 0.732 | 0.723 |
| D | 72 h | 101 | 0.738 | 0.823 | 0.843 |
| E | 24 h | 65 | 0.693 | 0.874 | 0.873 |
| E | 72 h | 90 | 0.766 | 0.917 | 0.951 |
| F | 24 h | 67 | 0.659 | 0.784 | 0.830 |
| F | 72 h | 76 | 0.680 | 0.814 | 0.899 |

Configurations were selected on validation data that included these hospitals, so these estimates may be slightly optimistic.

Negative control (training labels permuted 100 times, UBM + clinical, 72 h, scored on the validation set): mean AUROC 0.504 (2.5th–97.5th percentile 0.308–0.697).

### Supplementary Table S5. Test patients with usable EEG at all four time points (identical to the 12-h cohort)

| Hours | n (poor) | Clinical | qEEG | UBM | qEEG + clinical | UBM + clinical |
| --- | --- | --- | --- | --- | --- | --- |
| 12 h | 114 (72) | 0.837 (0.758–0.905) | 0.787 (0.702–0.870) | 0.824 (0.740–0.897) | 0.890 (0.815–0.951) | 0.871 (0.795–0.934) |
| 24 h | 114 (72) | 0.837 (0.757–0.903) | 0.869 (0.794–0.932) | 0.899 (0.840–0.949) | 0.876 (0.807–0.932) | 0.947 (0.906–0.978) |
| 48 h | 114 (72) | 0.836 (0.758–0.902) | 0.900 (0.834–0.955) | 0.919 (0.863–0.966) | 0.926 (0.876–0.967) | 0.945 (0.904–0.978) |
| 72 h | 114 (72) | 0.836 (0.758–0.902) | 0.902 (0.837–0.956) | 0.926 (0.873–0.973) | 0.910 (0.850–0.961) | 0.939 (0.892–0.977) |

### Supplementary Table S6. Descriptive subgroups at 72 h (test set)

| Subgroup | n (poor) | Clinical | qEEG | UBM | qEEG + clinical | UBM + clinical |
| --- | --- | --- | --- | --- | --- | --- |
| Out-of-hospital arrest | 233 (151) | 0.783 (0.718–0.844) | 0.861 (0.813–0.907) | 0.883 (0.839–0.924) | 0.871 (0.825–0.912) | 0.906 (0.868–0.940) |
| In-hospital arrest | 48 (34) | 0.716 (0.559–0.861) | 0.824 (0.693–0.930) | 0.821 (0.703–0.929) | 0.744 (0.575–0.884) | 0.784 (0.651–0.912) |
| Shockable rhythm | 122 (54) | 0.680 (0.585–0.775) | 0.816 (0.734–0.884) | 0.864 (0.792–0.925) | 0.809 (0.726–0.879) | 0.857 (0.784–0.919) |
| Non-shockable rhythm | 178 (144) | 0.690 (0.593–0.778) | 0.877 (0.820–0.925) | 0.874 (0.819–0.923) | 0.833 (0.765–0.894) | 0.872 (0.818–0.921) |
| Age <65 years | 175 (105) | 0.775 (0.705–0.841) | 0.884 (0.829–0.930) | 0.876 (0.823–0.922) | 0.881 (0.832–0.924) | 0.888 (0.838–0.931) |
| Age ≥65 years | 131 (97) | 0.729 (0.631–0.822) | 0.815 (0.740–0.879) | 0.879 (0.819–0.931) | 0.820 (0.745–0.888) | 0.888 (0.829–0.939) |
| Hospital A | 67 (35) | 0.802 (0.693–0.899) | 0.864 (0.763–0.945) | 0.922 (0.853–0.975) | 0.859 (0.751–0.948) | 0.948 (0.890–0.990) |
| Hospital B | 29 (22) | 0.792 (0.608–0.952) | 0.825 (0.654–0.960) | 0.870 (0.717–0.986) | 0.818 (0.653–0.960) | 0.870 (0.717–0.981) |
| Hospital C | 151 (104) | 0.715 (0.624–0.797) | 0.856 (0.792–0.912) | 0.893 (0.841–0.938) | 0.852 (0.788–0.909) | 0.896 (0.843–0.942) |
| Hospital D | 25 (15) | 0.840 (0.659–0.981) | 0.787 (0.584–0.947) | 0.687 (0.447–0.886) | 0.867 (0.714–0.987) | 0.773 (0.566–0.936) |
| Hospital E | 22 (18) | 0.917 (0.755–1.000) | 1.000 (1.000–1.000) | 0.944 (0.810–1.000) | 0.958 (0.825–1.000) | 0.903 (0.719–1.000) |
| Hospital F | 12 (8) | 0.656 (0.284–1.000) | 0.906 (0.630–1.000) | 0.906 (0.657–1.000) | 0.969 (0.818–1.000) | 0.875 (0.592–1.000) |

### Supplementary Table S7. Post hoc analyses on the test set (not specified in the analysis plan)

| Analysis | 12 h | 24 h | 48 h | 72 h |
|---|---|---|---|---|
| qEEG + clinical, logistic read-out: AUROC (95% CI) | 0.901 (0.837–0.952) | 0.861 (0.811–0.907) | 0.869 (0.828–0.908) | 0.878 (0.841–0.913) |
| UBM + clinical minus logistic comparator: ΔAUROC (DeLong P) | −0.030 (0.318) | 0.047 (0.012) | 0.041 (0.015) | 0.014 (0.417) |
| Patients with most recent usable EEG >6 h before target time: n (poor) | 0 (0) | 13 (8) | 50 (37) | 138 (91) |
| Restricted to EEG within 6 h: n (poor) | 114 (72) | 217 (141) | 239 (152) | 168 (111) |
| Restricted: UBM + clinical AUROC | 0.871 (0.795–0.934) | 0.918 (0.880–0.950) | 0.904 (0.865–0.938) | 0.913 (0.868–0.953) |
| Restricted: qEEG + clinical AUROC | 0.890 (0.815–0.951) | 0.817 (0.755–0.876) | 0.847 (0.794–0.895) | 0.894 (0.845–0.936) |
| Restricted: ΔAUROC (DeLong P) | −0.019 (0.634) | 0.101 (<0.001) | 0.056 (0.012) | 0.019 (0.434) |
| Zero-false-positive development threshold, UBM + clinical: true positives / poor; false positives / good | 0/72; 0/42 | 1/149; 0/81 | 3/189; 0/100 | 0/202; 0/104 |
| Zero-false-positive development threshold, qEEG + clinical: true positives / poor; false positives / good | 0/72; 0/42 | 18/149; 4/81 | 2/189; 0/100 | 5/202; 0/104 |
| Recording-timing model AUROC (alone; with clinical variables) | 0.623; 0.838 | 0.554; 0.770 | 0.587; 0.773 | 0.567; 0.780 |
| Clinical model AUROC (reference) | 0.837 | 0.781 | 0.768 | 0.773 |
| Usable hours ≤ target, median (IQR): good / poor | 8 (3–9) / 5 (2–7) | 12 (6–19) / 10 (5–15) | 30 (20–39) / 26 (16–35) | 45 (26–54) / 41 (24–51) |
| Accepted windows per hour, median: good / poor | 30.0 / 30.0 | 30.0 / 30.0 | 30.0 / 30.0 | 30.0 / 29.8 |

Logistic read-out: MEAN aggregation, refitted on development data without reselection. Restriction and the zero-false-positive threshold use the frozen test predictions. Differences are computed from unrounded AUROCs. Recording-timing model: logistic regression on the number of usable hours, first and most recent usable hour and the gap to the target time. Accepted windows: maximum 30 per hour.

### Supplementary Table S8. Version 1.0 configuration on the test set (evaluated before SAP v2.0)

| Hours | n | Clinical | Band power | UBM | UBM + clinical |
| --- | --- | --- | --- | --- | --- |
| 12 h | 109 | 0.829 | 0.692 | 0.864 | 0.887 |
| 24 h | 225 | 0.778 | 0.714 | 0.901 | 0.918 |
| 48 h | 264 | 0.758 | 0.693 | 0.908 | 0.918 |
| 72 h | 269 | 0.782 | 0.671 | 0.857 | 0.880 |

Version 1.0 used only the most recent recording hour before each time point, six spectral band features as the conventional comparator and logistic regression; it was evaluated once on the test set on 11 December 2026, before the version 2.0 analysis plan was written. Numbers differ from the main analysis because of its different inclusion rule.
